# Day-to-Day Variability in Wearable-Derived Heart Rate and Risk of Incident Hypertension

**DOI:** 10.64898/2026.12.29.26371545

**Authors:** Aaliya Ahamed, Qiaofeng Ye, Laura Etzel, Derek P. Spangler, Yogasudha Veturi, Idan Shalev

## Abstract

**Objective:** To examine whether day-to-day variability in wearable-derived heart rate is prospectively associated with incident hypertension.

**Methods:** This prospective cohort study used linked Fitbit and electronic health record data from the All of Us Research Program. Normotensive adults without prior hypertension diagnoses or first-line antihypertensive medications contributed heart rate data on ≥150 days of a 180-day characterization period. Day-to-day variability was the within-person standard deviation (SD) of daily mean heart rate, residualized on mean heart rate and standardized. Incident hypertension required blood pressure (BP) ≥140/90 mmHg on two dates ≥7 days apart. Cox models were adjusted for age, sex assigned at birth, body mass index, and race and ethnicity, then additionally for baseline systolic BP (SBP).

**Results:** During a median 3.1-year follow-up, 49 of 270 participants developed hypertension. Each 1-SD higher day-to-day variability (approximately 1.1 beats/min) was associated with incident hypertension (hazard ratio [HR] 1.43, 95% confidence interval [CI] 1.13-1.82; *P* = 0.003). The highest versus lowest quartile HR was 3.14 (95% CI 1.41-6.97). Estimates were similar after adjustment for mean heart rate, step count, step-count variability, or wear time. Adjustment for baseline SBP attenuated the association (HR 1.28, 95% CI 0.99-1.66; *P* = 0.057). Day-to-day variability was not associated with incident BP ≥130/80 mmHg (HR 0.96, 95% CI 0.75-1.21).

**Conclusions:** Greater day-to-day variability in wearable-derived heart rate was associated with incident hypertension independent of mean heart rate and step-based activity, with attenuation after baseline SBP adjustment. Larger studies should evaluate this measure as an adjunct to BP measurement.

## Introduction

Hypertension is a leading modifiable cardiovascular risk factor, and identifying normotensive adults likely to develop hypertension could allow earlier prevention [1,2]. Mean blood pressure (BP) defines hypertension, yet BP variability across timescales predicts cardiovascular events and mortality independently of the mean [3–5], suggesting that fluctuations in cardiovascular measures carry prognostic information beyond their average. Higher resting heart rate has also been associated with incident hypertension [6–8], and a meta-analysis estimated a 9% higher relative risk per 10 beats/min increase [9]. However, little is known about whether day-to-day variability in heart rate is also associated with future hypertension.

Heart rate, like BP, is regulated by interacting neurophysiological systems that operate across multiple timescales [10]. Heart rate variability (HRV) metrics characterize largely autonomically mediated fluctuations in interbeat intervals [11] over seconds to minutes or, in 24-hour recordings, over hours within a day [12]. Lower HRV, measured in the clinic or estimated by a smartwatch, has been associated with incident hypertension [13–15]. In contrast, day-to-day variability in heart rate may reflect slower dynamics of cardiovascular regulation, such as fluctuations in sympathetic activity, which is often elevated in early hypertension [16], and physiological responses to changing daily demands and stressors [17,18]. Greater day-to-day variability in home-measured heart rate has been associated with cardiovascular mortality independently of mean heart rate [19]. Day-to-day variability may therefore reflect aspects of regulation relevant to hypertension that neither resting heart rate nor HRV captures.

Consumer wearables passively record ambulatory heart rate, enabling assessment of day-to-day variability over months. However, daily heart rate is also sensitive to physical activity, sleep, acute illness [20], and device wear time. The All of Us Research Program links Fitbit data with electronic health records (EHRs) [21], but to our knowledge, prior studies using these data have focused on step counts, activity, and mean heart rate [22–24], rather than day-to-day variability in heart rate.

We examined whether day-to-day variability in heart rate, adjusted for mean heart rate, was associated with incident hypertension among initially normotensive adults, and whether the association persisted after accounting for physical activity and device wear time. Because baseline BP may both precede greater day-to-day variability in heart rate and predict incident hypertension, we also examined whether the association persisted after adjustment for baseline BP.

## Methods

### Study design and participants

We conducted a prospective cohort study (Figure 1) using the All of Us Research Program Controlled Tier Curated Data Repository (version C2024Q3R8). All of Us is a national, federally funded cohort linking EHRs, physical measurements, surveys and, for some participants, Fitbit data from their own devices [24–27]. All participants provided informed consent under the program protocol approved by the All of Us institutional review board. We analyzed de-identified data in the Researcher Workbench under the program’s Data and Statistics Dissemination Policy, which requires suppression of participant counts from 1 to 20; statistical tests used the unsuppressed data.

**Fig. 1:**
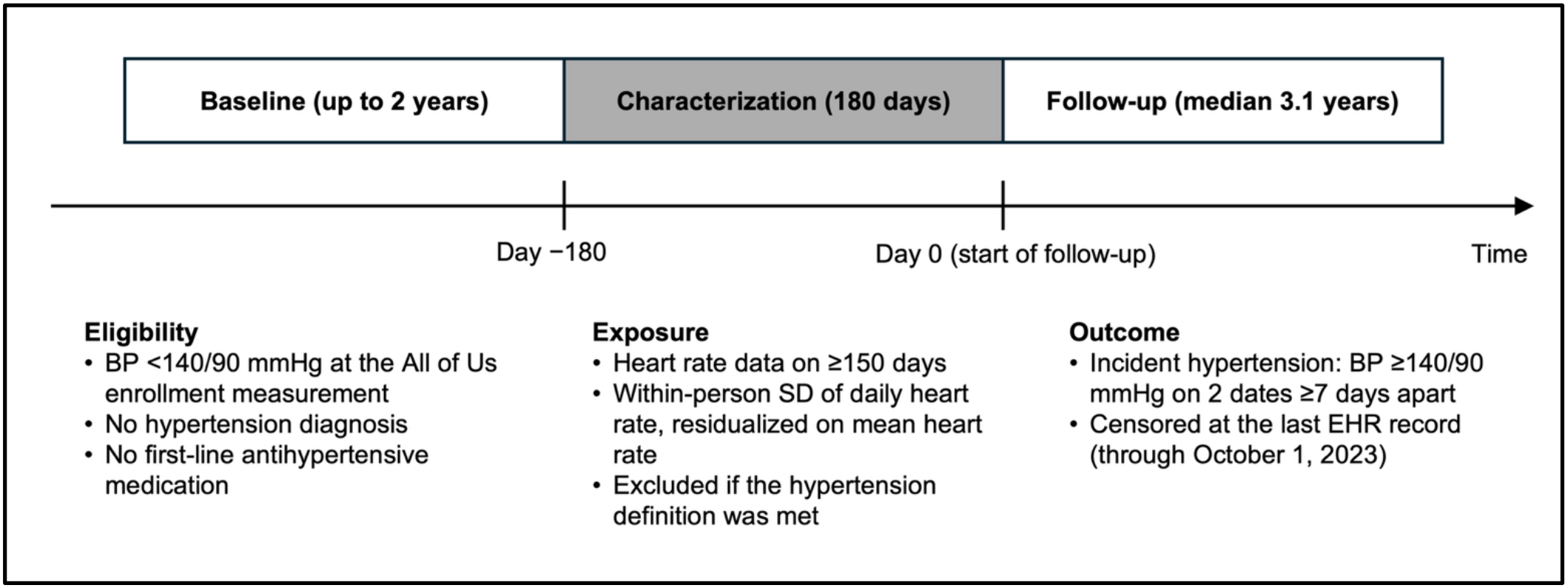
Study design and timeline Eligibility was assessed before the 180-day characterization period using the All of Us enrollment BP measurement (mean of three readings) within the preceding 2 years, hypertension diagnoses and first-line antihypertensive medication records. Day-to-day variability was derived from daily heart rate during characterization among participants with data on at least 150 of the 180 days; participants who met the hypertension definition during characterization were excluded. Follow-up began at Day 0 and ended at incident hypertension or the last EHR record. The timeline is not drawn to scale. BP, blood pressure; EHR, electronic health record; SD, standard deviation.

Of 53,812 participants with daily Fitbit heart rate data, eligible participants had BP below 140/90 mmHg at enrollment physical measurement (mean of three readings) within 2 years before the characterization period; EHR readings were not used to define baseline BP. We excluded participants with a hypertension diagnosis before wearable monitoring, identified from International Classification of Diseases, Tenth Revision, Clinical Modification (ICD-10-CM) categories I10-I13 or I15 or a condition name containing “hypertension” [28], and those with any record of a prespecified first-line antihypertensive medication before characterization [29,30] (Methods A and Table S1, Supplemental Digital Content 1, which contains the supplementary methods, code lists and additional analyses). Beta-blockers were not excluded because US guidelines do not recommend them as first-line therapy in the absence of specific indications [30]; their use was addressed in a sensitivity analysis. These criteria identified 446 participants. After requiring at least 150 observed heart rate days during the 180-day characterization period and excluding participants who met the outcome definition during that period, 270 participants remained in the primary risk set (Figure 2).

**Fig. 2:**
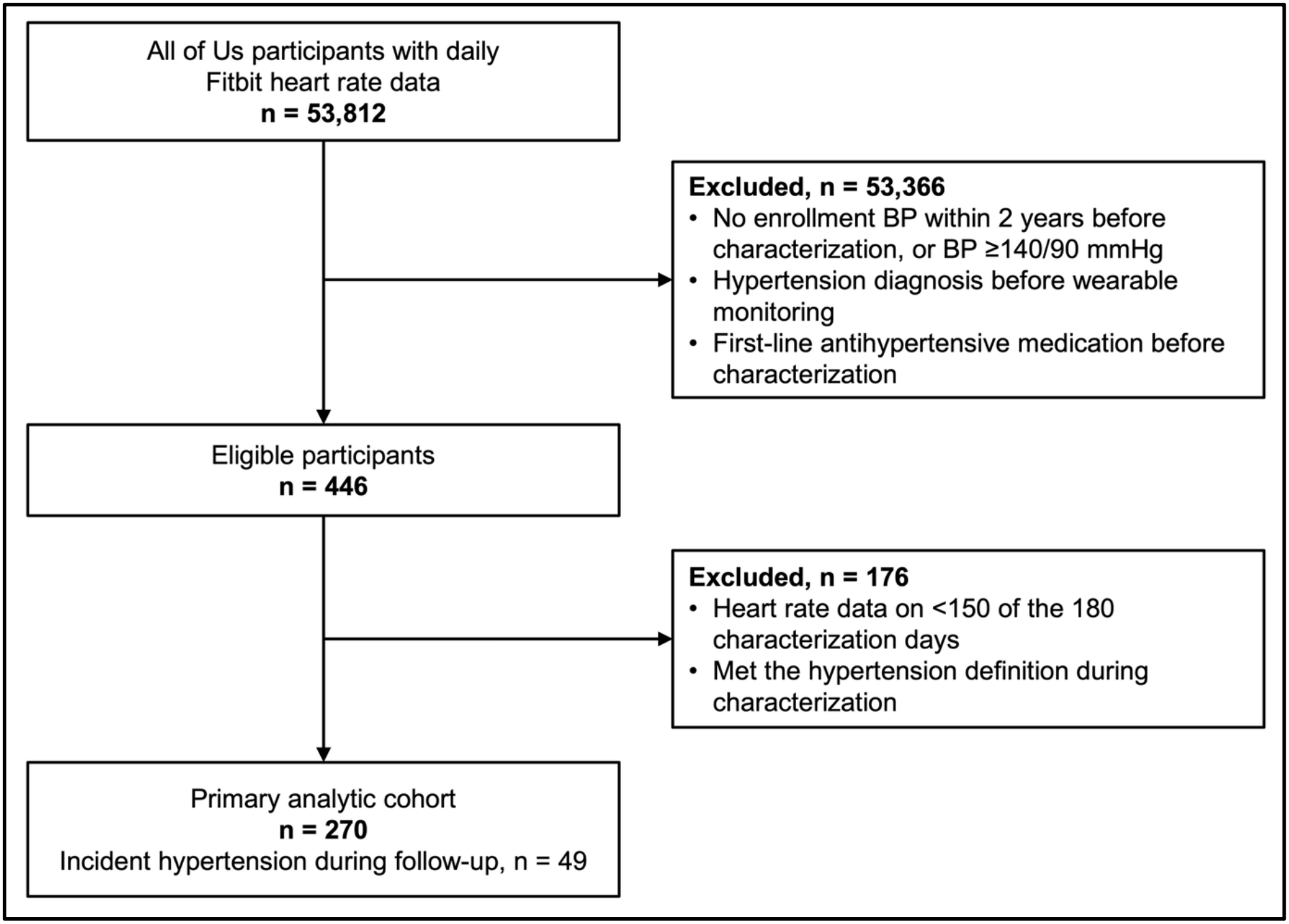
Participant flow diagram showing inclusion/exclusion criteria. Participants could meet more than one exclusion criterion. BP, blood pressure.

### Heart rate data and exposure

Fitbit devices estimate heart rate optically at the wrist [31]. Daily heart rate was the mean of all minute-level values on a calendar day and therefore spans rest, activity and sleep. Days with a mean outside 40-200 beats/min were excluded. Because Fitbit does not record wear time directly, no within-day wear threshold was applied in the primary analysis. The characterization period comprised 180 consecutive days from each participant’s first eligible day of heart rate data. For each participant, we calculated the mean and within-person standard deviation (SD) of daily heart rate. To separate variability from heart rate level, we regressed the standardized SD on standardized mean heart rate in the primary risk set and standardized the residuals, an approach also used for BP variability [3]. This residualized score, hereafter day-to-day variability, was the exposure; higher values indicate greater variability than expected for a person’s mean heart rate. Hazard ratios (HRs) are reported per 1-SD higher score (approximately 1.1 beats/min in within-person SD). A sensitivity analysis residualized the SD on a natural cubic spline of mean heart rate.

### Outcomes

Incident hypertension was defined as systolic BP (SBP) ≥140 mmHg or diastolic BP (DBP) ≥90 mmHg on at least two post-characterization dates ≥7 days apart, after averaging same-day readings; the event date was the second qualifying date (Methods C, Supplemental Digital Content 1). Readings during characterization did not count toward the outcome, and diagnosis codes were used only for exclusion. BP was measured during routine care, with a median of 5 post-characterization measurement dates (interquartile range [IQR] 2-11). Follow-up began at the end of characterization and ended at the event or the last EHR record, through October 1, 2023. A secondary analysis used the 130/80 mmHg threshold among 167 participants with baseline BP below 130/80 mmHg who did not meet this outcome during characterization, recomputing the exposure within this risk set (Table S2, Supplemental Digital Content 1).

### Covariates

Covariates were time-fixed: age at the start of characterization, sex assigned at birth, self-reported race and ethnicity (White, Black, Hispanic, Other), body mass index (BMI) from the physical measurement closest to characterization, and baseline SBP and DBP from the enrollment measurement. From Fitbit step counts during characterization, excluding days with fewer than 100 steps, we derived mean daily steps and the SD and coefficient of variation of daily steps.

### Statistical analysis

We summarized characteristics overall and by quartile of day-to-day variability (Table S3, Supplemental Digital Content 1) and compared included participants with the 176 eligible participants not included (Table S4, Supplemental Digital Content 1).

We fitted four sequentially adjusted Cox proportional hazards models: unadjusted (Model 1); adjusted for age and sex (Model 2); further adjusted for BMI and race and ethnicity (Model 3, primary); and further adjusted for baseline SBP (Model 4). Additional models added DBP alone, SBP and DBP jointly, mean arterial pressure, or SBP averaged with EHR readings from the 2 years before characterization to Model 3, and we assessed collinearity with baseline SBP (correlations and variance inflation factors) and incremental discrimination (Harrell’s C statistic; Methods E, Supplemental Digital Content 1).

Continuous covariates were standardized, and complete cases were analyzed (Methods D, Supplemental Digital Content 1). Day-to-day variability was also modeled in quartiles, with adjusted cumulative incidence curves and an ordinal trend test, and as a natural cubic spline compared with the linear term by likelihood-ratio test [32]. Proportional hazards were assessed with scaled Schoenfeld residuals [33].

To examine alternative explanations, we added to Model 3, in turn, mean heart rate, a within-person heart rate slope, mean daily steps alone or with step-count variability (SD or coefficient of variation), and household income. For device wear, we recalculated the exposure from days with at least 10 hours of heart rate data [21], adjusted for mean daily wear time (estimated as hours per day with heart rate data) [34] or observed days, and restricted the sample to participants with at least 170 observed days (Methods B, Supplemental Digital Content 1). For informed presence [35], we adjusted for pre-follow-up health care use and related BP measurement frequency to day-to-day variability. Other sensitivity analyses used alternative BMI specifications, censoring at the last BP measurement and multiple imputation, and excluded beta-blocker users and participants with broader first-line antihypertensive exposure.

Post hoc analyses examined effect modification by obesity (BMI ≥30 kg/m^2^, without continuous BMI in the model) and sex, temporal relationships between BP and day-to-day variability (Methods E and Table S5, Supplemental Digital Content 1), and other day-to-day wearable measures and alternative exposure definitions (Methods F, Supplemental Digital Content 1). Daily low heart rate (each day’s 10th percentile of minute-level values) served as a proxy for resting heart rate, which All of Us does not provide. Analyses used R 4.4.2 in the Researcher Workbench, with two-sided *P* < 0.05.

## Results

### Participant characteristics

Of the 270 participants (median age 44.0 years; median BMI 26.6 kg/m^2^; median baseline BP 118.7/75.0 mmHg), 49 developed incident hypertension over a median follow-up of 3.1 years (Table 1). Participants who developed hypertension were older and had higher BMI, higher baseline BP, and greater day-to-day variability, whereas mean daily heart rate and step-count measures were similar. Raw SD was weakly correlated with mean heart rate (r = 0.16) and nearly identical to the residualized measure (r = 0.99). Participants in higher quartiles of day-to-day variability were younger and had higher baseline SBP (Table S3, Supplemental Digital Content 1). Compared with the 176 excluded participants, those included were more likely to be White, had higher household income and slightly lower BMI, with similar age and baseline BP (Table S4, Supplemental Digital Content 1).

**Table 1.**
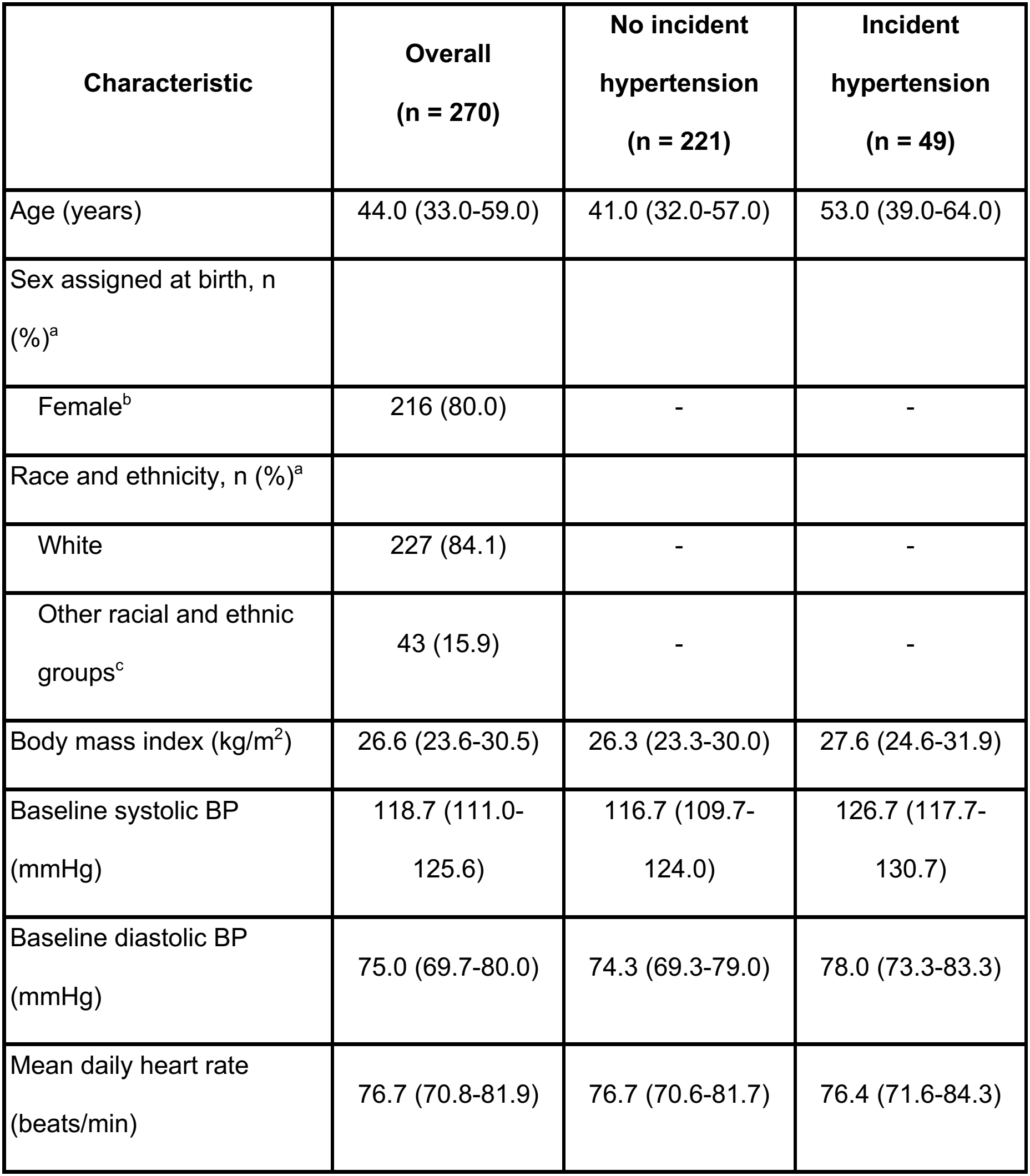
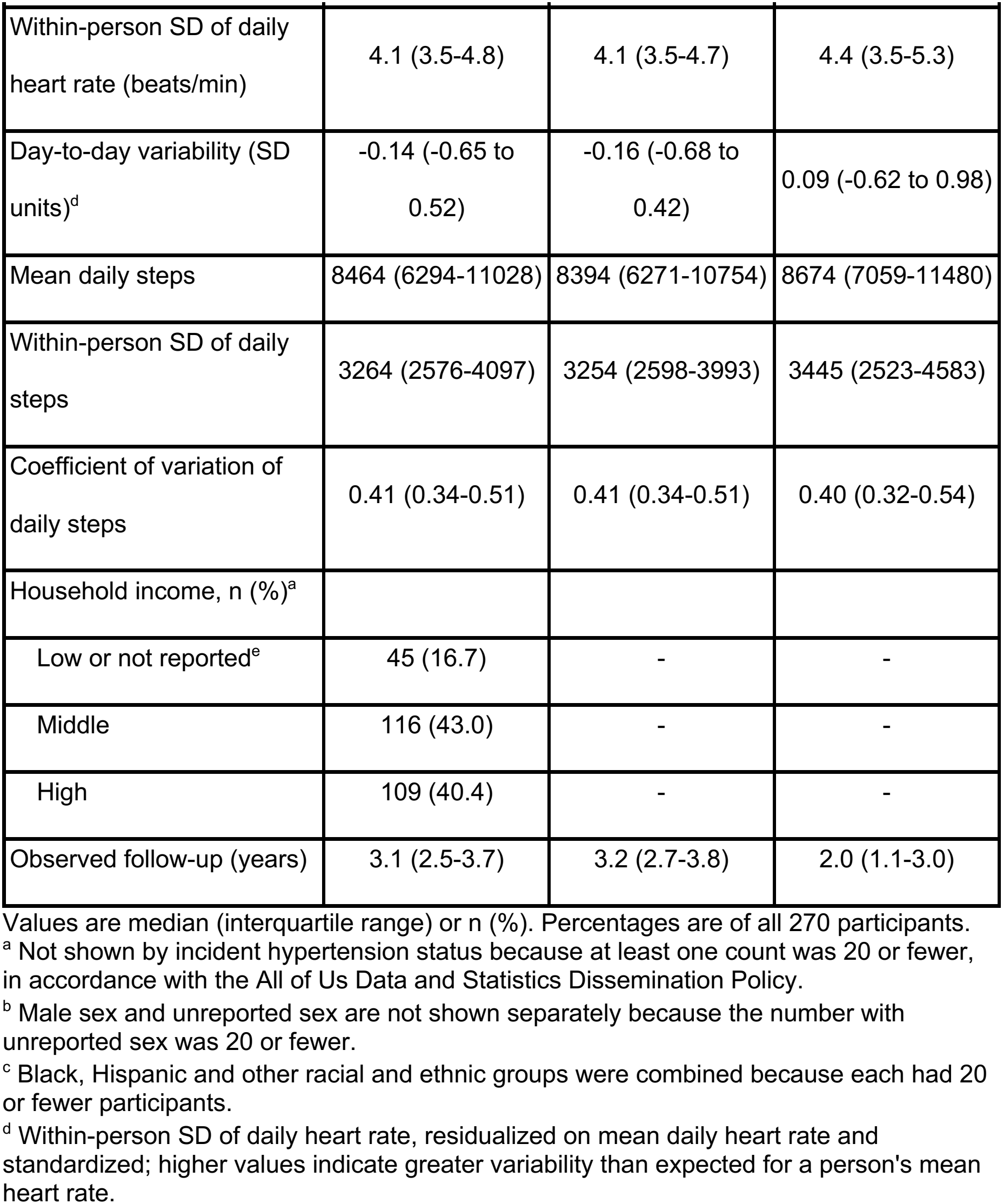
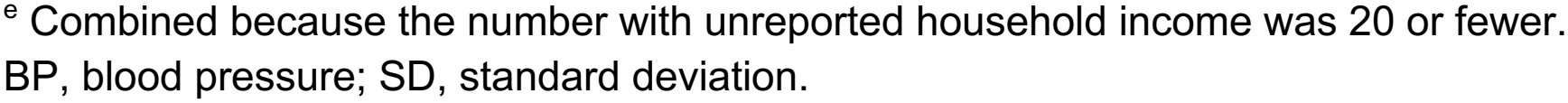
Characteristics of the participants by incident hypertension status.

### Day-to-day variability and incident hypertension

Each 1-SD higher day-to-day variability was associated with a higher hazard of incident hypertension in all models without BP adjustment, including the primary model (HR 1.43, 95% confidence interval [CI] 1.13-1.82; *P* = 0.003; Table 2). The proportional hazards assumption held (Table S6, Supplemental Digital Content 1). Adjustment for baseline SBP attenuated the estimate (HR 1.28, 0.99-1.66; *P* = 0.057). Joint adjustment for SBP and DBP attenuated the estimate similarly (HR 1.27, 0.98-1.65), whereas adjustment for DBP alone or mean arterial pressure did not (HRs 1.47 and 1.42; Table S7, Supplemental Digital Content 1). Baseline SBP averaged with prior EHR readings attenuated the estimate less than enrollment SBP alone (HR 1.33, 1.04-1.72). Day-to-day variability and baseline SBP were weakly correlated (r = 0.16; variance inflation factors ≤1.15). Adding day-to-day variability to the Model 4 covariates increased the C statistic from 0.735 to 0.744 (difference 0.009, 95% CI -0.003 to 0.046; likelihood-ratio *P* = 0.068).

**Table 2.** Association between day-to-day variability in heart rate and incident hypertension.

| **Model** | **HR (95% CI)** | ***P*** | **C statistic** |
|---|---|---|---|
| Model 1: unadjusted | 1.36 (1.07-1.72) | *0.011* | 0.573 |
| Model 2: age and sex assigned at birth | 1.42 (1.12-1.79) | *0.003* | 0.675 |
| Model 3 (primary): Model 2 + BMI and race and ethnicity | 1.43 (1.13-1.82) | *0.003* | 0.713 |
| Model 4: Model 3 + baseline systolic BP | 1.28 (0.99-1.66) | *0.057* | 0.744 |

Hazard ratios are per 1-SD higher day-to-day variability (within-person SD of daily heart rate, residualized on mean daily heart rate and standardized), from Cox proportional hazards models with follow-up starting at the end of the 180-day characterization period. Continuous covariates were standardized. All models included 49 incident hypertension events. Model 1 included all 270 participants; Models 2-4 included participants with complete covariate data. The C statistic is Harrell’s concordance.
BMI, body mass index; BP, blood pressure; CI, confidence interval; HR, hazard ratio; SD, standard deviation.

### Dose-response associations

Risk was concentrated in the highest quartile of day-to-day variability (HR 3.14, 95% CI 1.41-6.97, vs. the lowest; 2.25, 0.99-5.12, after BP adjustment), with no clear difference for the second and third quartiles (per-quartile HR 1.46, 1.12-1.90; *P* for trend = 0.005; Figure 3A). A natural cubic spline did not improve fit over the linear term (*P* = 0.62; Figure 3B).

**Fig. 3:**
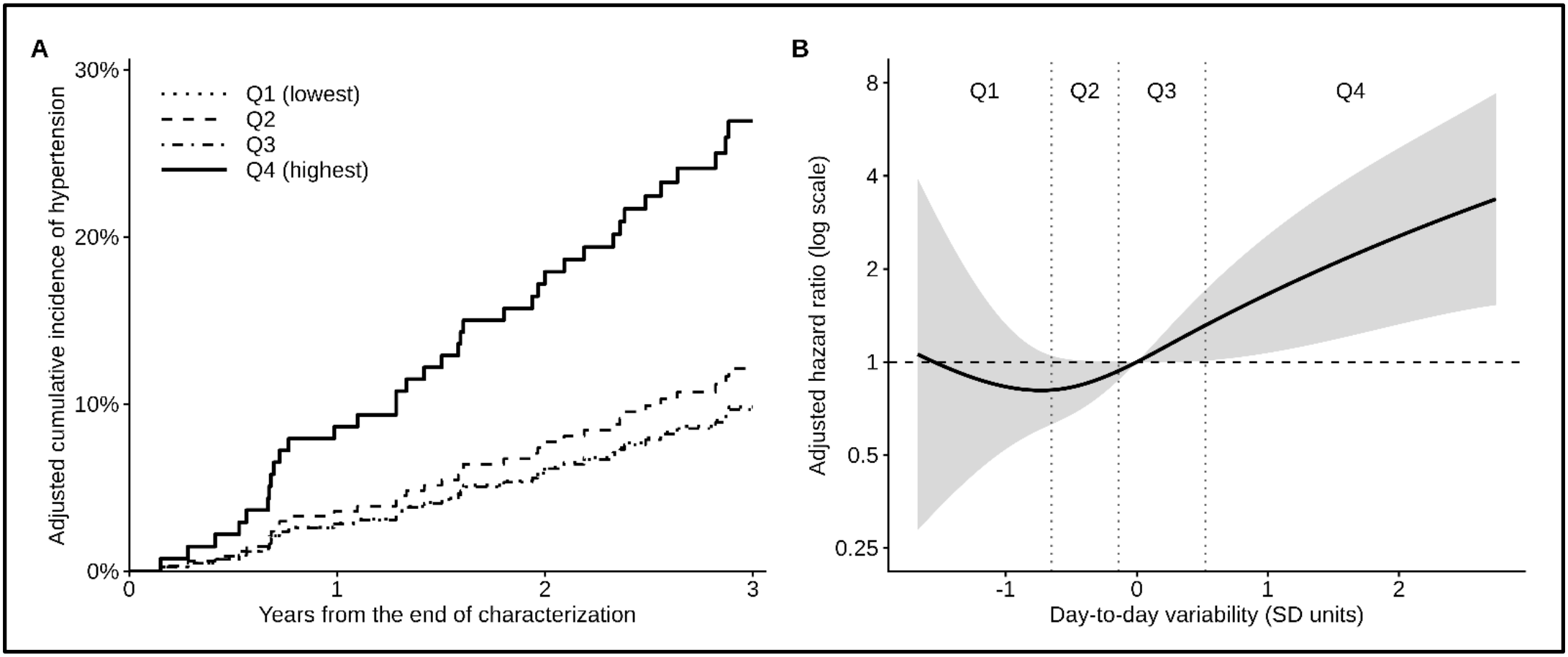
Day-to-day variability in heart rate and incident hypertension (A) Cumulative incidence of hypertension by quartile of day-to-day variability in heart rate, adjusted for age, sex assigned at birth, BMI, and race and ethnicity. Curves were estimated from a Cox model with variability quartile and these covariates, by assigning every participant to each quartile in turn and averaging their predicted curves, and are shown to 3 years, the last time point at which every quartile had more than 20 participants at risk. (B) Hazard ratio for incident hypertension across day-to-day variability from a Cox model with a natural cubic spline (3 degrees of freedom), adjusted for the same covariates. The solid line is the hazard ratio relative to 0 SD units and the shaded band its 95% CI; the curve spans the 1st to 99th percentiles, and dotted lines mark quartile boundaries. Day-to-day variability is the within-person SD of daily heart rate, residualized on mean heart rate and standardized. BMI, body mass index; CI, confidence interval; SD, standard deviation.

### Independence from mean heart rate and physical activity

Adding mean daily heart rate, which was not itself significantly associated with hypertension (HR 1.23, 95% CI 0.91-1.67), to the primary model left the estimate for day-to-day variability essentially unchanged (HR 1.42, 1.13-1.80), as did adding the heart rate slope (HR 1.43, 1.11-1.84). Day-to-day variability was weakly correlated with mean daily steps (ρ = -0.06) and modestly with step-count SD (ρ = 0.27) and coefficient of variation (ρ = 0.41; Table S8, Supplemental Digital Content 1). Adjustment for mean steps with either variability measure yielded HRs of 1.46 and 1.44, respectively.

### Robustness to device wear, health care utilization, and outcome ascertainment

Device wear was high (median 22.4 h of heart rate data per day; 98.6% of days with ≥10 h), and estimates were similar using valid days only or adjusting for wear time (both HR 1.44; Table S7, Supplemental Digital Content 1). Day-to-day variability was inversely correlated with the number of observed days (ρ = -0.31), but estimates were similar among participants with ≥170 days (n = 207) and after adjustment for observed days (HRs 1.45 and 1.48). Adjustment for pre-follow-up health care use yielded a similar association (HR 1.38, 1.09-1.74), while BP measurement frequency during follow-up was not correlated with day-to-day variability (ρ = -0.02). Excluding broader first-line exposure (HR 1.51, 1.18-1.94) or censoring non-events at their last BP measurement (HR 1.43) yielded similar estimates.

### Secondary and exploratory analyses

Day-to-day variability was not associated with incident BP ≥130/80 mmHg among 167 participants (HR 0.96, 95% CI 0.75-1.21; Table S2, Supplemental Digital Content 1). The remaining analyses were post hoc. Higher baseline SBP was associated with greater subsequent day-to-day variability (β 0.16 SD, 0.03-0.28), and day-to-day variability was associated with greater visit-to-visit SBP variability during follow-up (β 0.17 SD, 0.01-0.33), including among participants who did not develop hypertension, but not with mean follow-up SBP (Table S5, Supplemental Digital Content 1).

The association was stronger among participants with obesity (HR 2.73, 95% CI 1.50-4.96) than among those without (HR 1.24, 0.92-1.68; *P* for interaction = 0.015) and did not differ by sex (*P* for interaction = 0.90; Table S7, Supplemental Digital Content 1). Day-to-day variability in daily heart rate correlated with that in daily low heart rate (ρ = 0.68) and less with variability in activity and sleep (ρ ≤ 0.41); adjustment for each left the HR between 1.38 and 1.47, with a wider CI after adjustment for daily low heart rate (0.96-2.26; Tables S7 and S8, Supplemental Digital Content 1). Across sensitivity analyses and alternative exposure definitions without BP adjustment, excluding subgroup analyses, HRs ranged from 1.27 to 1.53.

## Discussion

Among initially normotensive adults, each 1-SD higher day-to-day variability in wearable-derived heart rate (approximately 1.1 beats/min in within-person SD) was associated with a 43% higher hazard of incident hypertension, with elevated risk concentrated in the highest quartile. The association remained largely unchanged after accounting for mean heart rate and its trend, physical activity, device wear, and health care use, but was attenuated after adjustment for baseline SBP. These findings suggest that day-to-day variability carries information about hypertension risk, although its incremental predictive value beyond baseline SBP remains uncertain.

Higher resting heart rate has been associated with incident hypertension [9], but the association with mean daily heart rate in our study was nonsignificant (HR 1.23 per SD), although statistical power was limited. Unlike resting heart rate, daily average heart rate encompasses sleep, rest, and activity, partly reflecting physical exertion [36,37]. Day-to-day variability in heart rate may carry information beyond mean heart rate, as visit-to-visit BP variability does beyond mean BP [5]. Previously, day-to-day variability in morning home-measured heart rate was associated with cardiovascular mortality independently of heart rate level and BP [19]. Our findings extend this work to incident hypertension using passively recorded heart rate.

Day-to-day variability and conventional HRV may capture different aspects of cardiovascular regulation. Whereas HRV quantifies fluctuations in interbeat intervals over recording periods of approximately 15 s to 24 h [12], our measure captures fluctuations in mean heart rate across days. Lower HRV has been associated with incident hypertension [14], whereas greater day-to-day variability in heart rate predicted higher risk in our study. One possible explanation is that greater day-to-day variability reflects less stable cardiovascular regulation, potentially involving incomplete recovery from everyday stressors, which has been linked to subsequent increases in BP [17].

Behavioral variation could partly explain the association. However, day-to-day variability was only modestly correlated with step-count variability, and adjustment for mean steps and variability in steps, activity intensity, and sleep had little effect on the association. Variability in daily mean heart rate correlated most strongly with variability in daily low heart rate, derived from the same minute-level data; their independent associations with hypertension remain uncertain.

Adjustment for baseline SBP attenuated the association, and adding day-to-day variability raised the C statistic only slightly. Despite their weak correlation, day-to-day variability and baseline SBP appear to share predictive information. Single-visit SBP may not capture usual BP, possibly leaving residual confounding. However, incorporating prior EHR readings into the average SBP measure did not further attenuate the association. Alternatively, higher BP and greater day-to-day variability may reflect early manifestations of a shared underlying process; BP adjustment may therefore remove biologically meaningful variation rather than reduce bias. Our exploratory analyses were consistent with this possibility. Higher baseline SBP was associated with greater subsequent day-to-day variability in heart rate, which was associated with greater visit-to-visit SBP variability during follow-up, but not higher mean SBP, including among participants who did not develop hypertension. In home measurements, day-to-day heart rate and BP variability were positively correlated [19]. Several processes could link heart rate and BP variability: repeated stress-related sympathetic activation, which raises heart rate and BP together; reduced baroreflex buffering, which would allow larger day-to-day swings in both; and early arterial stiffening, which increases BP variability and impairs the baroreflex [4]. These processes are not mutually exclusive and could potentially contribute to changes in cardiovascular regulation before sustained hypertension develops. These analyses were post hoc and partly conditioned on future outcome status, so we regard them as hypothesis-generating.

Day-to-day variability was not associated with incident BP ≥130/80 mmHg, but the smaller, separately constructed risk set with lower baseline BP limits direct comparison. The association appeared stronger among participants with obesity (HR 2.73 vs. 1.24), potentially reflecting the sympathetic activation and impaired baroreflex function that often accompany obesity [38], albeit in a post hoc analysis with few events, and requires replication.

Wearable heart rate data offer opportunities for clinical risk assessment. BP was recorded on a median of five dates during follow-up, compared with near-continuous heart rate measurements during characterization. About 29% of U.S. adults use wearable devices, and most would share these data with clinicians [39]. Given its overlap with baseline SBP, day-to-day variability may be more useful for identifying candidates for home BP monitoring than as a standalone risk marker. Smartwatches can already screen for existing hypertension using wrist sensor signals without directly measuring BP [40]. If validated, day-to-day variability could help identify risk before hypertension develops.

Strengths of this study include non-overlapping characterization and outcome periods, which reduce concern about reverse causation; an outcome requiring BP ≥140/90 mmHg on two separate dates; and months of near-continuous passive measurements. We also acknowledge several limitations. First, although Cox models may perform adequately with fewer than 10 events per parameter [41], the 49 events limited precision, particularly for subgroup analyses and assessment of independence from baseline SBP. Second, participants voluntarily shared Fitbit data, and those included were more often White and higher-income than those excluded, potentially limiting generalizability [21,34]. Third, Fitbit-derived pulse rate is estimated by proprietary photoplethysmography algorithms and may be affected by motion artifact [31]. Device model, HRV and resting heart rate were unavailable, and residualization addressed only the linear dependence of SD on mean heart rate. The SD also ignores the temporal order of daily values, but average real variability yielded a similar estimate (Table S7, Supplemental Digital Content 1). Fourth, routine clinical BP measurements may have resulted in missed cases or differential detection [35]; however, BP measurement frequency was not correlated with day-to-day variability. Fifth, baseline hypertension may have been misclassified due to single-visit BP assessment and undocumented antihypertensive use. Lastly, residual confounding by smoking, prevalent cardiovascular, metabolic or neurological disease, psychotropic medications, acute illness, diet, caffeine, alcohol and sleep is possible, and the observational design cannot establish causation or clinical utility. Future studies should combine wearable heart rate data with repeated home or ambulatory BP monitoring in larger, more diverse cohorts, use devices that report resting heart rate, HRV and wear time, and evaluate incremental predictive value beyond baseline BP. Longitudinal assessment of heart rate and BP variability could clarify their temporal relationship and underlying mechanisms.

In conclusion, greater day-to-day variability in wearable-derived heart rate was associated with incident hypertension among initially normotensive adults after accounting for mean heart rate and step-based physical activity measures, but its independence from baseline SBP was not established. These findings support further evaluation of day-to-day variability in passively recorded heart rate as an adjunct to BP measurement for early identification of hypertension risk.

## Supporting information

Supplemental Digital Content 1

## Acknowledgments

We gratefully acknowledge All of Us participants for their contributions, without whom this research would not have been possible. We also thank the National Institutes of Health’s All of Us Research Program for making available the participant data examined in this study. During manuscript preparation, the first author used Claude (Anthropic) to edit text, and ChatGPT (GPT-4o; OpenAI) to improve conciseness and clarity. The first author ran and verified all analyses, reviewed all text, and takes full responsibility for the content.

## Data Availability

This study used data from the All of Us Research Program’s Controlled Tier Dataset (Curated Data Repository version C2024Q3R8), available to authorized users on the Researcher Workbench. Analysis code is available from the corresponding author on request.

## CRediT authorship contribution statement

**Aaliya Ahamed:** Conceptualization, Methodology, Software, Validation, Formal analysis, Investigation, Data curation, Writing – original draft, Writing – review & editing, Visualization, Project administration. **Qiaofeng Ye:** Writing – review & editing. **Laura Etzel:** Writing – review & editing. **Derek Spangler:** Methodology, Writing – review & editing. **Yogasudha Veturi:** Methodology, Writing – review & editing. **Idan Shalev:** Conceptualization, Resources, Writing – review & editing, Supervision, Project administration.

