## Supplemental Digital Content 1 for "Day-to-Day Variability in Wearable-Derived Heart Rate and Risk of Incident Hypertension"


Note on suppressed values: In accordance with the All of Us Data and Statistics Dissemination Policy [1], counts of 1 to 20, and values from which such counts could be derived, are not shown; they appear as a hyphen (-) in the tables. CC denotes complete-case analyses of the primary cohort. Sample sizes may differ across models because of missing covariate data. Exact sample sizes are suppressed where reporting them would disclose counts of 1 to 20. All statistical tests used the full data.

### Supplementary Methods

#### A. Prevalent hypertension and medication exposure

Prevalent hypertension was identified from condition records dated before the first day of heart rate data, using the diagnosis codes and text criterion in Table S1. The text criterion also captured diagnoses recorded under other vocabularies, including the International Classification of Diseases, Ninth Revision, Clinical Modification (ICD-9-CM). However, it could additionally identify conditions not necessarily indicating established systemic arterial hypertension, such as pulmonary, borderline, pregnancy-related, or white-coat hypertension. These records were included in the prevalent hypertension exclusion. Medication exposure was defined from recorded start dates, because stop dates and adherence were not reliably available. Because the 16 prespecified medications did not include every agent in their classes, a sensitivity analysis excluded participants with any record, before or during the characterization period, in the Anatomical Therapeutic Chemical (ATC) classes listed in Table S1, including combination products. Baseline beta-blocker use was defined from ATC class C07 before the characterization period.

#### B. Fitbit data and device wear

Fitbit data in All of Us are the daily and minute-level outputs of Fitbit’s proprietary algorithms; raw sensor data are not available [2,3]. Participants share data from their own devices or, through the Wearables Enhancing All of Us Research (WEAR) study, from devices provided by the program. No characterization period overlapped or followed a WEAR consent date, so the exposure came only from personally owned devices. The minimum of 150 observed days (83% of the 180-day period) balanced stable estimation of within-person variability against retention of participants. In the valid-day sensitivity analysis, the mean, standard deviation (SD) and exposure were recalculated from days with at least 10 hours of heart rate data, and the analysis was repeated among participants with at least 150 such days. Mean daily wear time was estimated as the mean number of hours per day with heart rate data. Days with fewer than 100 steps were excluded from the step-count measures only, not from the heart rate exposure.

#### C. Outcome ascertainment

All participants had at least one blood pressure (BP) measurement after the characterization period, and the median interval between measurement dates was 74 days. The 7-day separation ensured that the two qualifying dates came from separate encounters rather than a single visit. Because hypertension could be detected only at a BP measurement, a sensitivity analysis censored non-events at their last BP measurement instead of their last electronic health record (EHR) entry. The secondary analysis at the American College of Cardiology/American Heart Association stage 1 threshold (130/80 mmHg) [4] used the same definition and censoring rules in a separate risk set, because the primary cohort included participants whose baseline BP was already at or above 130/80 mmHg (Table S2).

#### D. Missing data

Sex assigned at birth, household income and mean daily step count were each missing for 20 or fewer participants (less than 8%). In a sensitivity analysis, missing values were imputed by predictive mean matching (30 datasets) from a model including the exposure, all model covariates, household income, mean daily steps, the event indicator and the Nelson–Aalen cumulative hazard [5]. Continuous variables were standardized within each completed dataset, and estimates were pooled with Rubin’s rules [6].

#### E. Additional analyses

Model 3 was the reference for all sensitivity analyses (Table S7). Body mass index (BMI) was also modeled categorically or as a stratification factor, and annual household income was grouped as low (less than $35,000), middle ($35,000–$99,999), or high ($100,000 or more), based on All of Us survey responses. Adding mean heart rate to a model with residualized day-to-day variability is equivalent to modeling raw SD and mean heart rate jointly. The heart rate slope was each participant’s standardized regression slope of daily heart rate on time during characterization. Perceived Stress Scale scores, available for a subset of participants, were added to Model 3 in a sensitivity analysis (Table S7). In a further sensitivity analysis, baseline systolic BP (SBP) was averaged over the enrollment measurement and all EHR measurement dates in the 2 years before the characterization period (same-day readings averaged; median 4 dates, interquartile range [IQR] 2-9, among the 220 participants with any); participants without EHR readings kept the enrollment value.

Variance inflation factors were calculated in Model 4. Harrell’s C statistic was calculated for Model 4 with and without day-to-day variability, and the 95% confidence interval (CI) for the difference was estimated using 1,000 bootstrap resamples (percentile method). A likelihood-ratio test assessed improvement in model fit after adding day-to-day variability. Pre-follow-up health care use was the number of days with any EHR encounter from 2 years before the characterization period through its end. BP measurement frequency during follow-up was related to day-to-day variability by Spearman correlation. Interaction terms with obesity and with sex were tested by likelihood-ratio tests. In post hoc linear regressions (Table S5), day-to-day variability was regressed on baseline SBP and, separately, diastolic BP; mean SBP in the first 2 years of follow-up was regressed on day-to-day variability, adjusting for baseline SBP; and, among participants with at least 3 BP measurement dates in that period, the SD of SBP across dates was regressed on day-to-day variability, also adjusting for mean follow-up SBP and the log number of dates, overall and among participants without incident hypertension. All models included the Model 3 covariates.

#### F. Additional day-to-day wearable measures (post hoc)

Alternative definitions of day-to-day variability, each residualized on mean daily heart rate and standardized, were average real variability (mean absolute difference between consecutive days) [7], the SD around each participant’s linear trend, the SD after removing the day-of-week pattern, and the median absolute deviation. Because Fitbit’s resting heart rate and heart rate variability are not available in All of Us, daily low heart rate was the 10th percentile of minute-level heart rate on days with at least 10 hours of data; within-day variability was the mean daily SD of minute-level heart rate.

Activity measures were daily sedentary, lightly active and moderate-to-vigorous physical activity (MVPA) minutes on days with at least 100 steps. Sleep measures were the duration, efficiency and midpoint of the main sleep period on nights with at least 60 minutes asleep; the SD of sleep duration corresponds to the sleep irregularity measure used in previous All of Us research [8], and the SD of sleep midpoint was nearly identical to a circular SD ($\rho = 0.98$). Each measure required at least 30 qualifying days or nights. Each domain was added to Model 3 in turn and compared with Model 3 in the same participants (Table S7); correlations are shown in Table S8.

### Supplementary Tables

**Table S1.** Definitions used to identify prevalent hypertension and antihypertensive medication exposure.

#### A. Prevalent hypertension (condition records dated before the first day of heart rate data)

| ICD-10-CM category or criterion | Description |
| --- | --- |
| I10 | Essential (primary) hypertension |
| I11 | Hypertensive heart disease |
| I12 | Hypertensive chronic kidney disease |
| I13 | Hypertensive heart and chronic kidney disease |
| I15 | Secondary hypertension |
| Text criterion | Condition name containing the term “hypertension” (not case-sensitive) |

#### B. Prespecified first-line antihypertensive medications (eligibility exclusion)

| Medication class | Medication | OMOP concept ID |
| --- | --- | --- |
| ACE inhibitor | benazepril | 1335471 |
| | enalapril | 1341927 |
| | lisinopril | 1308216 |
| | moexipril | 1310756 |
| | trandolapril | 1342439 |
| Angiotensin receptor blocker | candesartan | 1351557 |
| | eprosartan | 1346686 |
| | irbesartan | 1347384 |
| | olmesartan | 40226742 |
| | telmisartan | 1317640 |
| Thiazide or thiazide-like diuretic | chlorthalidone | 1395058 |
| | hydrochlorothiazide | 974166 |
| | metolazone | 907013 |
| Calcium channel blocker | amlodipine | 1332418 |
| | nicardipine | 1318137 |
| | nifedipine | 1318853 |

#### C. ATC classes (medication sensitivity analyses)

| ATC code | ATC class name | Medication class |
| --- | --- | --- |
| *Broader first-line medication analysis (records before or during the characterization period)* | | |
| C09A | ACE inhibitors, plain | ACE inhibitor |
| C09B | ACE inhibitors, combinations | ACE inhibitor |
| C09C | Angiotensin II receptor blockers, plain | Angiotensin receptor blocker |
| C09D | Angiotensin II receptor blockers, combinations | Angiotensin receptor blocker |
| C08 | Calcium channel blockers | Calcium channel blocker |
| C03A | Low-ceiling diuretics, thiazides | Thiazide diuretic |
| C03B | Low-ceiling diuretics, excluding thiazides | Thiazide-like and other low-ceiling diuretics (e.g., chlorthalidone, indapamide, metolazone) |

| ATC code | ATC class name | Medication class |
| --- | --- | --- |
| *Beta-blocker analysis (records before the characterization period)* | | |
| C07 | Beta blocking agents | Beta-blocker |

Panel A: codes include all subcodes; diagnosis records were used only for exclusion. Panel B: RxNorm ingredients (All of Us Controlled Tier, version C2024Q3R8). Panel C: each class includes all descendant drug concepts, including combination products.

ACE, angiotensin-converting enzyme; ATC, Anatomical Therapeutic Chemical Classification System; ICD-10-CM, International Classification of Diseases, Tenth Revision, Clinical Modification; OMOP, Observational Medical Outcomes Partnership.

**Table S2.** Day-to-day variability in heart rate and incident blood pressure ≥130/80 mmHg.

| Censoring of non-events | Risk set, N | Events | HR (95% CI) | *P* |
|---|---|---|---|---|
| Last EHR record (primary) | 167 | 83 | 0.96 (0.75-1.21) | 0.709 |
| Last BP measurement | 167 | 83 | 0.97 (0.75-1.24) | 0.797 |

Risk set: participants with baseline BP below 130/80 mmHg who did not meet the ≥130/80 mmHg definition during characterization. HRs are per 1-SD higher day-to-day variability, recomputed within this risk set, adjusted for age, sex assigned at birth, BMI, and race and ethnicity (complete cases, differing from the risk set by 20 or fewer).

BMI, body mass index; BP, blood pressure; CI, confidence interval; EHR, electronic health record; HR, hazard ratio; SD, standard deviation.

**Table S3.** Participant characteristics by quartile of day-to-day variability in heart rate.

| Characteristic | Quartile 1 (lowest) | Quartile 2 | Quartile 3 | Quartile 4 (highest) | *P* |
| --- | --- | --- | --- | --- | --- |
| Participants (n) | 68 | 68 | 67 | 67 | |
| Day-to-day variability (SD units) | -1.06 (-1.24 to -0.86) | -0.47 (-0.57 to -0.27) | 0.16 (0.00 to 0.36) | 1.13 (0.75 to 1.58) | <0.001 |
| Within-person SD of daily heart rate (beats/min) | 3.1 (2.9-3.4) | 3.8 (3.5-4.0) | 4.5 (4.2-4.7) | 5.5 (5.1-6.0) | <0.001 |
| Mean daily heart rate (beats/min) | 77.4 (72.0-81.9) | 76.1 (69.3-82.9) | 77.4 (72.6-81.6) | 76.0 (70.4-80.6) | 0.63 |
| Age (years) | 58.0 (41.0-66.0) | 40.0 (31.8-55.0) | 43.0 (32.0-54.0) | 38.0 (31.5-55.5) | <0.001 |
| Sex assigned at birth | - | - | - | - | 0.30 |
| Race and ethnicity | - | - | - | - | 0.011 |
| Body mass index ($kg/m^2$) | 26.1 (23.6-29.6) | 25.1 (23.2-30.9) | 27.3 (24.8-29.7) | 27.6 (23.7-31.3) | 0.31 |
| Baseline systolic BP (mmHg) | 116.8 (110.7-124.7) | 117.0 (109.9-123.3) | 117.3 (110.8-124.0) | 123.0 (114.3-130.0) | 0.010 |
| Baseline diastolic BP (mmHg) | 74.8 (69.3-81.7) | 74.2 (67.8-79.4) | 74.0 (69.7-78.7) | 75.7 (70.2-79.7) | 0.56 |
| Mean daily steps | 8675 (6359-10539) | 8253 (6835-11342) | 8364 (6003-11039) | 8120 (6193-11203) | 0.92 |
| Within-person SD of daily steps | 2753 (2229-3393) | 3424 (2918-3995) | 3579 (2728-4124) | 3742 (2438-4952) | <0.001 |
| Coefficient of variation of daily steps | 0.34 (0.28-0.43) | 0.40 (0.34-0.49) | 0.44 (0.37-0.52) | 0.45 (0.38-0.59) | <0.001 |
| Household income | - | - | - | - | 0.37 |
| Perceived Stress Scale score[a] | 14.0 (6.0-21.0) | 10.0 (7.0-18.5) | 16.0 (12.0-22.5) | 15.5 (9.0-20.0) | 0.081 |

Values are median (interquartile range) unless otherwise indicated. Quartiles of day-to-day variability were formed in the primary cohort (N = 270). P values are from Kruskal-Wallis tests for continuous variables and Fisher exact tests for categorical variables, computed from the full data. -, distribution not shown because at least one cell contained 20 or fewer participants (All of Us Data and Statistics Dissemination Policy).

[a] Available for a subset of participants.

BP, blood pressure; SD, standard deviation.

**Table S4.** Characteristics of included participants and eligible participants who were not included.

| Characteristic | Included (N = 270) | Not included (N = 176) | Absolute SMD | *P* |
| --- | --- | --- | --- | --- |
| Age (years) | 44.0 (33.0-59.0) | 46.0 (32.0-58.0) | 0.04 | 0.75 |
| Sex assigned at birth | - | - | - | 0.27 |
| Race and ethnicity, n (%) | | | 0.20 | 0.048 |
| White | 227 (84.1) | 134 (76.1) | | |
| Other racial and ethnic groups | 43 (15.9) | 42 (23.9) | | |
| Body mass index ($kg/m^2$) | 26.6 (23.6-30.5) | 27.5 (24.4-31.8) | 0.19 | 0.063 |
| Obesity (BMI ≥30 $kg/m^2$), n (%) | 74 (27.4) | 59 (33.5) | 0.13 | 0.17 |
| Baseline systolic BP (mmHg) | 118.7 (111.0-125.6) | 117.5 (109.7-124.8) | 0.05 | 0.43 |
| Baseline diastolic BP (mmHg) | 75.0 (69.7-80.0) | 74.8 (69.2-81.4) | 0.05 | 0.70 |
| Perceived Stress Scale score[a] | 14.0 (8.0-21.0) | 15.0 (8.5-21.0) | 0.09 | 0.42 |
| Household income | - | - | - | 0.008 |

Values are median (interquartile range) unless otherwise indicated. Not included: the 176 participants who met the baseline BP, prevalent hypertension and medication criteria but had fewer than 150 observed heart rate days or met the outcome definition during characterization. P values are from Wilcoxon rank-sum tests for continuous variables and Fisher exact tests for categorical variables, computed from the full data. -, distribution not shown because at least one category contained 20 or fewer participants (All of Us Data and Statistics Dissemination Policy).

[a] Available for a subset of participants.

BMI, body mass index; BP, blood pressure; SMD, standardized mean difference.

**Table S5.** Exploratory analyses of blood pressure and day-to-day variability in heart rate over time.

| Outcome | Predictor | N | $\beta$ (95% CI) | *P* |
| --- | --- | --- | --- | --- |
| Day-to-day variability | Baseline systolic BP | CC | 0.16 (0.03 to 0.28) | 0.012 |
| Day-to-day variability | Baseline diastolic BP | CC | -0.02 (-0.14 to 0.10) | 0.77 |
| Mean systolic BP, first 2 years of follow-up | Day-to-day variability | 232 | 0.01 (-0.11 to 0.12) | 0.91 |
| Visit-to-visit SD of systolic BP, first 2 years of follow-up[a] | Day-to-day variability | 156 | 0.17 (0.01 to 0.33) | 0.038 |
| Visit-to-visit SD of systolic BP, first 2 years of follow-up, participants without incident hypertension[a] | Day-to-day variability | - | 0.32 (0.10 to 0.54) | 0.004 |

Post hoc linear regressions; hypothesis-generating. $\beta$ is the SD-unit difference in the outcome per 1-SD higher predictor. All models were adjusted for age, sex assigned at birth, BMI, and race and ethnicity; follow-up BP models also for baseline systolic BP, and variability models also for mean follow-up systolic BP and the log number of measurement dates. CC, complete cases of the primary cohort. -, not shown because it would allow a count of 1 to 20 to be derived.

[a] Among participants with at least 3 BP measurement dates in the first 2 years of follow-up.

BMI, body mass index; BP, blood pressure; CI, confidence interval; SD, standard deviation.

**Table S6.** Tests of the proportional hazards assumption in the primary model.

| Covariate | $\chi^2$ | df | *P* |
| --- | --- | --- | --- |
| Day-to-day variability | 0.73 | 1 | 0.39 |
| Age | 0.78 | 1 | 0.38 |
| Sex assigned at birth | 0.27 | 1 | 0.60 |
| Body mass index | 0.01 | 1 | 0.92 |
| Race and ethnicity | 2.54 | 3 | 0.47 |
| Global | 3.83 | 7 | 0.80 |

Tests are based on scaled Schoenfeld residuals from the primary Cox model (Model 3) [9].
$\chi^2$, chi-square statistic; df, degrees of freedom.

**Table S7.** Sensitivity and additional analyses of day-to-day variability in heart rate and incident hypertension.

| Analysis | N | Events | HR (95% CI) | *P* |
| --- | --- | --- | --- | --- |
| Primary model (Model 3, reference) | CC | 49 | 1.43 (1.13-1.82) | 0.003 |
| *Baseline blood pressure* | | | | |
| + Baseline systolic BP (Model 4) | CC | 49 | 1.28 (0.99-1.66) | 0.057 |
| + Baseline diastolic BP | CC | 49 | 1.47 (1.15-1.89) | 0.002 |
| + Baseline systolic and diastolic BP | CC | 49 | 1.27 (0.98-1.65) | 0.075 |
| + Baseline mean arterial pressure | CC | 49 | 1.42 (1.10-1.82) | 0.007 |
| + Baseline systolic BP averaged with prior EHR readings | CC | 49 | 1.33 (1.04-1.72) | 0.025 |
| Quartile 4 vs. quartile 1, + baseline systolic and diastolic BP[a] | CC | 49 | 2.25 (0.99-5.12) | 0.053 |
| Per-quartile trend, + baseline systolic and diastolic BP[a] | CC | 49 | 1.29 (0.99-1.68) | 0.057 |
| *Heart rate level and trend* | | | | |
| + Mean daily heart rate | CC | 49 | 1.42 (1.13-1.80) | 0.003 |
| + Heart rate slope[b] | CC | 49 | 1.43 (1.11-1.84) | 0.006 |
| Day-to-day variability residualized on a spline of mean heart rate | CC | 49 | 1.41 (1.11-1.81) | 0.006 |
| *Physical activity* | | | | |
| + Mean daily steps | CC | 49 | 1.46 (1.16-1.84) | 0.001 |
| + Mean daily steps and SD of daily steps | CC | 49 | 1.46 (1.13-1.89) | 0.003 |
| + Mean daily steps and coefficient of variation of daily steps | CC | 49 | 1.44 (1.11-1.86) | 0.005 |
| *Device wear and data completeness* | | | | |
| Exposure from valid days only[c] | CC | 49 | 1.44 (1.15-1.82) | 0.002 |
| Exposure from valid days only, at least 150 valid days[c] | - | - | 1.39 (1.09-1.76) | 0.008 |
| + Mean daily wear time | CC | 49 | 1.44 (1.13-1.82) | 0.003 |
| At least 170 observed heart rate days | 207 | - | 1.45 (1.09-1.92) | 0.010 |
| + Number of observed heart rate days | CC | 49 | 1.48 (1.16-1.88) | 0.002 |
| *Outcome ascertainment and health care use* | | | | |
| Non-events censored at last BP measurement | CC | 49 | 1.43 (1.13-1.82) | 0.003 |
| + Pre-follow-up health care use[d] | CC | 49 | 1.38 (1.09-1.74) | 0.007 |
| *Medication* | | | | |
| Excluding baseline beta-blocker users | 240 | - | 1.53 (1.17-2.00) | 0.002 |
| Excluding broader first-line antihypertensive exposure (ATC classes) | 244 | - | 1.51 (1.18-1.94) | 0.001 |
| *Covariate specification and missing data* | | | | |
| BMI modeled categorically | CC | 49 | 1.46 (1.14-1.86) | 0.002 |
| Stratified by BMI category | CC | 49 | 1.44 (1.12-1.86) | 0.005 |
| + Household income | CC | - | 1.36 (1.05-1.75) | 0.018 |
| + Perceived Stress Scale score[e] | 172 | 28 | 1.45 (1.05-1.98) | 0.023 |
| Multiple imputation of missing covariates | 270 | 49 | 1.44 (1.13-1.82) | 0.003 |
| *Effect modification (post hoc)*[f] | | | | |
| With obesity (BMI ≥30 $kg/m^2$) | 74 | - | 2.73 (1.50-4.96) | 0.001 |

| Analysis | N | Events | HR (95% CI) | *P* |
| --- | --- | --- | --- | --- |
| Without obesity | - | - | 1.24 (0.92-1.68) | 0.163 |
| *P* for interaction, obesity | | | | 0.015 |
| Female | - | - | 1.41 (1.02-1.96) | 0.039 |
| Male | - | - | 1.46 (1.04-2.04) | 0.030 |
| *P* for interaction, sex | | | | 0.90 |
| *Other day-to-day wearable measures (post hoc)* | | | | |
| + Daily low heart rate, mean and SD[g] | CC | 49 | 1.47 (0.96-2.26) | 0.076 |
| + Within-day variability in heart rate[g] | CC | 49 | 1.42 (1.12-1.81) | 0.004 |
| + Sedentary minutes, mean and SD[h] | - | 49 | 1.38 (1.07-1.77) | 0.013 |
| + Lightly active minutes, mean and SD[h] | - | 49 | 1.44 (1.11-1.87) | 0.006 |
| + MVPA minutes, mean and SD[h] | - | 49 | 1.43 (1.08-1.90) | 0.012 |
| Primary model, participants with sleep data (reference)[h] | - | - | 1.43 (1.12-1.82) | 0.004 |
| + Sleep duration, mean and SD[h] | - | - | 1.38 (1.05-1.82) | 0.021 |
| + Sleep efficiency, mean and SD[h] | - | - | 1.43 (1.11-1.82) | 0.005 |
| + Sleep midpoint SD[h] | - | - | 1.42 (1.11-1.82) | 0.006 |
| *Alternative definitions of day-to-day variability (post hoc)*[i] | | | | |
| Average real variability | CC | 49 | 1.47 (1.12-1.91) | 0.005 |
| SD around each participant’s linear trend | CC | 49 | 1.41 (1.08-1.82) | 0.011 |
| SD after removal of the day-of-week pattern | CC | 49 | 1.41 (1.11-1.78) | 0.005 |
| Median absolute deviation | CC | 49 | 1.27 (0.98-1.63) | 0.066 |

HRs are per 1-SD higher day-to-day variability, from Cox models adjusted for age, sex assigned at birth, BMI, and race and ethnicity (Model 3), with the addition or change shown in each row; added continuous variables were standardized. CC, complete cases of the primary cohort. -, not shown because the value is, or would allow derivation of, a count of 1 to 20 (All of Us Data and Statistics Dissemination Policy).

[a] HR for quartile 4 vs. quartile 1, or per one-quartile increase.

[b] The slope itself was not associated with incident hypertension (HR per 1-SD 0.88, 95% CI 0.65-1.18) and violated the proportional hazards assumption ($P = 0.006$).

[c] Days with at least 10 hours of heart rate data (median 176 valid days per participant, IQR 166-179); the valid-day exposure correlated with the primary exposure at $r = 0.99$.

[d] Log number of EHR encounter dates before follow-up (median 14, IQR 7-31). Median BP measurement dates per year of follow-up were 2.02, 2.30, 2.01 and 1.75 across day-to-day variability quartiles 1 to 4 (Spearman correlation with continuous day-to-day variability, $\rho = -0.02$, $P = 0.70$).

[e] Available for a subset of participants.

[f] Interaction terms were tested with likelihood-ratio tests; the obesity model did not include continuous BMI. Event counts by subgroup are not shown because at least one subgroup had 20 or fewer events.

[g] Daily low heart rate is the 10th percentile of each day’s minute-level heart rate; within-day variability is the mean daily SD of minute-level heart rate. Both were calculated on days with at least 10 hours of data.

[h] Each measure required at least 30 qualifying days or nights, and models were fitted to participants with the relevant measure. In participants with activity data, the primary model estimate was unchanged (HR 1.43, 95% CI 1.13-1.82).

[i] Each measure replaced the primary exposure after residualization on mean daily heart rate and standardization; HRs are per 1-SD higher value. Correlations of these residualized measures with the primary exposure were 0.72, 0.95, 0.98 and 0.90, respectively.

ATC, Anatomical Therapeutic Chemical Classification System; BMI, body mass index; BP, blood pressure; CI, confidence interval; EHR, electronic health record; HR, hazard ratio; IQR, interquartile range; MVPA, moderate-to-vigorous physical activity; SD, standard deviation.

**Table S8.** Spearman correlations among variability measures from the wearable device.

| Measure | 1 | 2 | 3 | 4 | 5 | 6 | 7 | 8 | 9 | 10 | 11 | 12 |
|---|---|---|---|---|---|---|---|---|---|---|---|---|
| *Heart rate* | | | | | | | | | | | | |
| 1. Day-to-day variability (primary exposure) | | | | | | | | | | | | |
| 2. Within-person SD of daily heart rate | 0.98 | | | | | | | | | | | |
| 3. Average real variability of daily heart rate | 0.71 | 0.72 | | | | | | | | | | |
| 4. Daily low heart rate, SD | 0.68 | 0.75 | 0.47 | | | | | | | | | |
| 5. Within-day variability in heart rate | 0.19 | 0.16 | 0.28 | -0.04 | | | | | | | | |
| *Physical activity* | | | | | | | | | | | | |
| 6. Daily step count, SD | 0.27 | 0.24 | 0.33 | 0.10 | 0.47 | | | | | | | |
| 7. Daily step count, coefficient of variation | 0.41 | 0.40 | 0.33 | 0.25 | -0.31 | 0.17 | | | | | | |
| 8. Sedentary minutes, SD | 0.41 | 0.42 | 0.43 | 0.35 | -0.01 | 0.13 | 0.21 | | | | | |
| 9. Lightly active minutes, SD | 0.30 | 0.31 | 0.38 | 0.35 | 0.08 | 0.40 | 0.08 | 0.45 | | | | |
| 10. MVPA minutes, SD | 0.35 | 0.31 | 0.44 | 0.08 | 0.62 | 0.71 | -0.02 | 0.18 | 0.20 | | | |
| *Sleep* | | | | | | | | | | | | |
| 11. Sleep duration, SD | 0.37 | 0.39 | 0.34 | 0.37 | -0.21 | -0.10 | 0.27 | 0.41 | 0.13 | -0.02 | | |
| 12. Sleep efficiency, SD | 0.11 | 0.11 | 0.10 | 0.08 | -0.09 | -0.11 | 0.07 | 0.20 | -0.02 | -0.07 | 0.42 | |
| 13. Sleep midpoint, SD | 0.37 | 0.39 | 0.39 | 0.37 | -0.18 | -0.10 | 0.24 | 0.46 | 0.17 | -0.03 | 0.78 | 0.39 |

Post hoc. Spearman correlations (pairwise complete observations) within the 180-day characterization period (Supplementary Methods F); column numbers refer to the numbered measures. The Pearson correlation between measures 1 and 2 was 0.99, as reported in the main text. Activity and sleep measures were missing for 20 or fewer participants. Correlations of day-to-day variability with the corresponding mean levels were close to zero: mean daily heart rate, -0.03; daily low heart rate, -0.11; daily step count, -0.06; MVPA minutes, 0.09; sleep duration, 0.00; sleep efficiency, 0.00.

MVPA, moderate-to-vigorous physical activity; SD, standard deviation.
